# Smaller hippocampal volume is indirectly associated with a larger brain age gap through DTI-ALPS in left-sided temporal lobe epilepsy with hippocampal sclerosis

**DOI:** 10.64898/2026.12.14.26370393

**Authors:** Yaotian Gao, Ailina Hailati, Zhoukang Wu, Liangjiecheng Huang, Guozheng Wang, Aobo Chen, Yinbao Qi, Ruobing Qian, Zhiqiang Zhang, Xiaosong He

**Author notes:** **Corresponding author:** Xiaosong He, PhD, Department of Psychology, University of Science and Technology of China, Hefei, Anhui, China.

## Abstract

**Objective:** To examine how ipsilateral hippocampal volume and the diffusion tensor image analysis along the perivascular space (DTI-ALPS) index relate to structural brain age gap (BAG) in unilateral temporal lobe epilepsy with hippocampal sclerosis (TLE-HS), including the statistical indirect association through DTI-ALPS.

**Methods:** This single-center cross-sectional study included 65 patients with left-sided TLE-HS, 70 with right-sided TLE-HS, and 65 healthy controls. We used covariate-adjusted Welch-type models for group comparisons and multiple linear regression with Benjamini–Hochberg false discovery rate (FDR) correction for within-group associations. In each patient group, we estimated the exploratory indirect association between ipsilateral hippocampal volume and BAG through ipsilateral DTI-ALPS using 50000 participant-level bootstrap resamples.

**Results:** Both patient groups exhibited smaller ipsilateral hippocampi and higher BAGs than controls (+4.28 years in left-sided TLE-HS; +2.46 years in right-sided TLE-HS; both *P* ≤ 0.011). Left-hemisphere DTI-ALPS was lower in both patient groups in the full sample, whereas right-sided TLE-HS showed lower DTI-ALPS bilaterally across age sensitivity analyses. In left-sided TLE-HS, a one-control-standard-deviation (SD) smaller ipsilateral hippocampus was associated with a 1.31-year larger BAG (95% confidence interval [CI] 0.43 to 2.20, *q* = 0.012), and lower ipsilateral DTI-ALPS tracked both smaller hippocampal volume and larger BAG (*q* = 0.010 and *q* = 0.012). No pairwise slope difference between patient groups survived FDR correction. The indirect estimate was −0.380 years per control SD in left-sided TLE-HS (95% bootstrap CI −0.751 to −0.088) and −0.023 in right-sided TLE-HS (−0.166 to 0.124), with a left-minus-right difference of −0.357 (−0.755 to −0.039).

**Significance:** These findings identify ipsilateral DTI-ALPS as a candidate imaging correlate linking focal hippocampal atrophy to whole-brain structural age deviation in left-sided TLE-HS and motivate longitudinal testing of temporal ordering.

**Plain Language Summary:** We used brain MRI to study people with temporal lobe epilepsy and scarring of the hippocampus, a structure important for memory. Compared to healthy volunteers, patients with scarring on either side had brains that appeared structurally older than their chronological age. Among patients with left-sided scarring, a smaller hippocampus and an MRI marker of water movement near perivascular fluid pathways were both associated with an older-appearing brain. Longitudinal imaging studies are needed to test whether these local changes precede broader brain aging over time.

## Introduction

Structural abnormalities in temporal lobe epilepsy with hippocampal sclerosis (TLE-HS) extend beyond the epileptogenic hippocampus. Specifically, multicenter magnetic resonance imaging (MRI) studies demonstrate widespread extrahippocampal cortical thinning^1^ alongside more extensive white matter diffusion abnormalities in patients with earlier seizure onset and longer disease duration.^2^ To summarize how whole-brain structure deviates from age-typical patterns, neuroimaging studies use the brain age gap (BAG), defined as MRI-predicted brain age minus chronological age.^3^ Across T1-weighted MRI cohorts in epilepsy, larger BAGs have been reported in drug-resistant focal epilepsy and TLE-HS, whereas evidence of an increase is less clear in newly diagnosed focal epilepsy.^4, 5^ Consistent with these reports, an ENIGMA-Epilepsy preprint found higher BAGs in both left- and right-sided TLE-HS compared to healthy controls.^6^ Collectively, these group differences raise the question of whether, within unilateral TLE-HS, larger whole-brain BAG accompanies greater ipsilateral hippocampal atrophy.

Perivascular fluid exchange offers a candidate link between focal mesial temporal pathology and distributed structural changes. In rodent tracer studies, perivascular pathways support cerebrospinal–interstitial fluid exchange and solute clearance.^7^ Moreover, arterial pulsation promotes perivascular influx, and interstitial solute clearance increases during sleep.^8, 9^ In human temporal lobe epilepsy (TLE), a surgical series including patients with and without hippocampal sclerosis found that greater deposition of corpora amylacea (polyglucosan bodies linked to impaired waste clearance) in the temporal cortex and hippocampus was associated with longer disease duration after accounting for age at surgery.^10^

In vivo, diffusion tensor image analysis along the perivascular space (DTI-ALPS) uses directional water diffusivities near the body of the lateral ventricles as a noninvasive proxy for perivascular fluid diffusion.^11^ Under standardized protocols, DTI-ALPS exhibits good cross-scanner and test–retest reproducibility.^12^ A meta-analysis found lower DTI-ALPS in focal epilepsy compared to controls (pooled mean difference −0.175).^13^ Beyond case–control differences, pairwise links have been reported with both focal hippocampal structure and brain age: ipsilateral DTI-ALPS was positively associated with hippocampal volume in unilateral TLE-HS,^14^ and left-hemisphere DTI-ALPS showed a weak inverse association with T1-based BAG in cognitively unimpaired adults.^15^ However, whether ipsilateral hippocampal volume, DTI-ALPS, and T1-derived BAG covary within unilateral TLE-HS, and whether DTI-ALPS retains an association with BAG after accounting for ipsilateral hippocampal volume given that both T1-derived measures share local hippocampal anatomy, remains unclear.

Here, we combined structural and diffusion MRI to examine how hippocampal volume, DTI-ALPS, and BAG relate in left- and right-sided TLE-HS compared to healthy controls. Because left- and right-sided TLE-HS show distinct extrahippocampal structural and network alterations^1, 16^ as well as hemispheric differences in DTI-ALPS,^17^ we evaluated each lesion side separately. We hypothesized that smaller ipsilateral hippocampal volume would be associated with a larger BAG, and that lower ipsilateral DTI-ALPS would be associated with both smaller hippocampal volume and larger BAG. First, we compared hemispheric DTI-ALPS, hippocampal volume, and BAG across groups. Second, we evaluated within-group pairwise associations and tested whether patient slopes differed by lesion side. Last, we estimated the exploratory statistical indirect association between ipsilateral hippocampal volume and BAG through ipsilateral DTI-ALPS separately in each patient group. Clarifying these cross-sectional relationships may help evaluate perivascular diffusion as a candidate imaging correlate connecting focal hippocampal injury to whole-brain structural aging in TLE-HS.

## Methods

### Study design and participants

This single-center cross-sectional study was approved by the Institutional Review Board of Jinling Hospital, Nanjing University School of Medicine. Written informed consent was obtained from all participants. Eligible patients were consecutively included from those undergoing presurgical evaluation at Jinling Hospital between July 2009 and July 2021 who had the required MRI data. Diagnosis of unilateral TLE-HS combined clinical, imaging, and electrophysiological findings based on the 2017 International League Against Epilepsy classification framework.^18^ Eligible participants were excluded when required images did not meet quality criteria. The final analysis included 65 patients with left-sided TLE-HS (TLE-HS-L), 70 with right-sided TLE-HS (TLE-HS-R), and 65 healthy volunteers recruited during the same period (HC). Age, sex, and all analyzed imaging variables were available for all 200 participants. Disease duration (months) was available for all 135 patients and was converted to years and subtracted from recorded age to estimate age at seizure onset.

### MRI acquisition and preprocessing

All participants were scanned on a 3.0 T Siemens MAGNETOM TrioTim scanner with an eight-channel head coil. T2-weighted fluid-attenuated inversion recovery and diffusion-weighted images were reviewed for additional lesions. The standard axial single-shot echo-planar diffusion sequence used repetition time 6100 ms, echo time 93 ms, flip angle 90°, field of view 240 × 240 mm², 45 contiguous 3-mm slices, anterior-to-posterior phase encoding, and four repetitions of one *b* = 0 volume plus 30 directions at *b* = 1000 s/mm² (124 volumes). Sagittal 3D magnetization-prepared rapid gradient-echo T1-weighted images used 1-mm isotropic voxels (repetition time 2300 ms, flip angle 9°, 176 slices; Table S1).

Diffusion preprocessing used QSIPrep 1.1.1,^19^ comprising Marchenko–Pastur principal component analysis (MP-PCA) denoising,^20^ removal of partial Fourier-induced Gibbs ringing (RPG),^21^ FSL *eddy* affine motion and eddy-current correction,^22^ and fieldmap-free symmetric normalization (SyN) susceptibility distortion correction.^23^ A rigid transform aligned the diffusion reference to the T1-weighted image, and preprocessed images were resampled to 1.2-mm isotropic voxels in individual anterior commissure–posterior commissure (ACPC) space.

### DTI-ALPS index

Hemisphere-specific DTI-ALPS indices were computed using an automated Taoka pipeline.^11, 24^ Diffusion tensors were fitted to preprocessed ACPC images with FSL 6.0.7 *dtifit*. Fractional anisotropy (FA) maps were registered to the 1-mm JHU-ICBM FA template via 12-parameter FLIRT affine alignment, and the transform was applied to tensor images. Fixed spherical regions of interest (ROIs; 2.5-mm radius) sampled projection fibers of the superior corona radiata (SCR) and association fibers of the superior longitudinal fasciculus (SLF) bilaterally at the lateral ventricular body. For each hemisphere, DTI-ALPS was computed from mean diagonal diffusivities as (*D*_xx,SCR_ + *D*_xx,SLF_) / (*D*_yy,SCR_ + *D*_zz,SLF_); bilateral DTI-ALPS averaged both hemispheres. Two investigators (Y.G. and Z.W.) visually checked registration and ROI placement in all 200 included participants.

### Hippocampal volume, intracranial volume, and laterality

T1-weighted images were processed with CAT12 12.9 (r2577) in SPM12 (r7771) using affine and nonlinear Shooting registration to the MNI152NLin2009cAsym template.^25^ Hippocampal gray matter volumes (mL) were extracted from Neuromorphometrics labels 47 (right) and 48 (left).^26^ Total intracranial volume (TIV, mL) summed gray matter, white matter, and cerebrospinal fluid volumes.

Left and right hippocampal volumes and DTI-ALPS indices were separately converted to *z* scores using the corresponding-hemisphere mean and sample standard deviation (SD) in the 65 controls (Table S5). Group comparisons retained anatomical side. Within-group analyses used the hemisphere ipsilateral to sclerosis in patients; in controls, left and right values were averaged first and standardized against the bilateral control mean and sample SD.

### Brain age gap

Whole-brain structural age was estimated via BrainAGE.^27, 28^ Affine-registered CAT12 gray matter (rp1) and white matter (rp2) maps were resampled at 4- and 8-mm resolution and smoothed at 4- and 8-mm full-width at half-maximum, forming eight combinations reduced by principal component analysis for Gaussian process regression. The normative adult training sample included 2757 individuals (549 OASIS-3, 547 IXI, 651 Cam-CAN, 494 SALD, and 516 NKIe). Eight predictions were combined using inverse squared mean absolute error weights.

Brain-age estimation relied solely on T1-weighted tissue maps and excluded diffusion metrics. Raw BAG equaled predicted minus chronological age. We fitted the linear raw BAG–age trend in the 65 controls, subtracted this trend from every participant’s raw BAG, and centered values on the control mean. All analyses used this age-adjusted BAG (years), where positive values indicate older-appearing whole-brain structure relative to age-specific controls.

### Statistical analysis

#### General framework and descriptive tests

Baseline comparisons used Welch’s analysis of variance (age, TIV), Pearson’s chi-squared test (sex), and Welch’s *t* tests (disease duration, estimated onset age). Analyses ran in Python 3.12.16 using NumPy 2.5.5, SciPy 1.17.1, and statsmodels 0.15.0.^29^ Linear models used ordinary least squares; within-group inference used residual mean square, two-sided Student’s *t* tests, and pointwise 95% confidence intervals (CIs). We report *P* and *q* values to three decimal places (< 0.001 when smaller), with decisions based on unrounded values at a multiplicity-adjusted threshold of 0.05.

#### Group comparisons and age sensitivity analyses

Separate models compared HC, TLE-HS-L, and TLE-HS-R on left and right DTI-ALPS, BAG, and left and right hippocampal volume, adjusting for age and sex (plus TIV for hippocampal volume). Adjusted means were evaluated at sample covariate means. Allowing unequal group variances, we estimated group-specific residual variances from within-group regressions and propagated them through contrasts.^30^ Omnibus tests used the Welch–James *F* approximation;^31^ adjusted means and pairwise contrasts used Welch–Satterthwaite *t* tests and intervals. Benjamini–Hochberg false discovery rate (FDR) correction covered the five omnibus tests,^32^ and Holm correction covered the three pairwise contrasts per outcome.^33^ Sensitivity analyses added a centered quadratic age term (all 200 participants) or restricted linear-age models to the common age range of 19–40 years.

#### Pairwise associations and lesion-side interactions

Within each group, separate regressions modeled hippocampal volume–DTI-ALPS, DTI-ALPS–BAG, and hippocampal volume–BAG associations, adjusting for age and sex (plus TIV for hippocampal models). Partial *r* summarized residual correlation. Benjamini–Hochberg FDR correction covered all nine within-group slope tests as one family. Predictor-by-lesion-side interactions tested patient-group slope differences using identical covariates and Welch–Satterthwaite variance propagation (three tests in one Benjamini–Hochberg family). Pearson’s *r* quantified the unadjusted linear correlation between disease duration and ipsilateral DTI-ALPS *z* scores across the 135 patients.

#### Exploratory statistical indirect association

Separately in TLE-HS-L and TLE-HS-R, we estimated the cross-sectional indirect association from ipsilateral hippocampal volume to BAG through ipsilateral DTI-ALPS using ordinary least squares adjusted for age, sex, and TIV. Constituent equations defined paths *a* (hippocampus to DTI-ALPS), *b* (DTI-ALPS to BAG given hippocampus), *c* (total hippocampus to BAG), and *c*′ (direct hippocampus to BAG given DTI-ALPS), each tested via two-sided *t* tests. Uncertainty in the product *a* × *b* was estimated via nonparametric bootstrap resampling:^34^ each patient group was resampled 50000 times at the participant level with replacement to derive pointwise 95% percentile CIs for each indirect estimate and for the left-minus-right difference across paired replicates. A sensitivity analysis added disease duration to all equations.

## Results

### Participant characteristics

The study included 200 participants: 65 HC (aged 19–40 years), 65 TLE-HS-L (18–51 years), and 70 TLE-HS-R (18–55 years; Table 1). Controls were younger on average and had larger TIV than either patient group (both omnibus *P* < 0.001), whereas sex distribution was comparable across groups (*P* = 0.731). The two patient groups had similar disease duration (*P* = 0.880) and estimated age at onset (*P* = 0.772).

**Table 1.** Participant demographic, clinical, and intracranial volume characteristics.

| **Characteristic** | **HC (*n* = 65)** | **TLE-HS-L (*n* = 65)** | **TLE-HS-R (*n* = 70)** | **Statistic** | ***P*** |
|---|---|---|---|---|---|
| Age, years | 23.9 (4.4) | 30.7 (9.7) | 31.5 (9.3) | *F*(2, 116.03) = 27.45 | < 0.001 |
| Sex, female/male, *n* | 32/33 | 33/32 | 39/31 | χ<sup>2</sup>(2) = 0.63 | 0.731 |
| Disease duration, months | — | 155.7 (129.7) | 158.9 (115.4) | *t*(128.35) = −0.15 | 0.880 |
| Estimated age at onset, years | — | 17.7 (10.5) | 18.3 (11.1) | *t*(132.98) = −0.29 | 0.772 |
| Total intracranial volume, mL | 1514.0 (125.0) | 1422.7 (132.5) | 1397.3 (147.6) | *F*(2, 131.24) = 14.29 | < 0.001 |

Continuous variables are presented as mean (standard deviation). Age and total intracranial volume were compared across the three groups using Welch’s analysis of variance. Sex distribution was compared using Pearson’s chi-squared test. Disease duration and estimated age at onset (chronological age minus disease duration in years) were compared between patient groups using two-sample Welch’s *t* tests. HC, healthy controls; TLE-HS-L, left-sided temporal lobe epilepsy with hippocampal sclerosis; TLE-HS-R, right-sided temporal lobe epilepsy with hippocampal sclerosis.

### Group differences in DTI-ALPS, hippocampal volume, and BAG

We first examined whether hemispheric DTI-ALPS, hippocampal volume, and BAG differed across groups using covariate-adjusted Welch-type models. All five omnibus tests survived FDR correction (left DTI-ALPS *F*(2, 133.15) = 3.90, *q* = 0.023; right DTI-ALPS *F*(2, 132.11) = 8.83; BAG *F*(2, 127.17) = 9.77; left hippocampus *F*(2, 112.04) = 74.72; right hippocampus *F*(2, 117.85) = 82.88; remaining four *q* < 0.001; Figure 1). Adjusted differences in DTI-ALPS and hippocampal volume are in corresponding-hemisphere control SDs; CIs are pointwise, and pairwise *P* values are Holm-adjusted within outcome.

**Figure 1.**
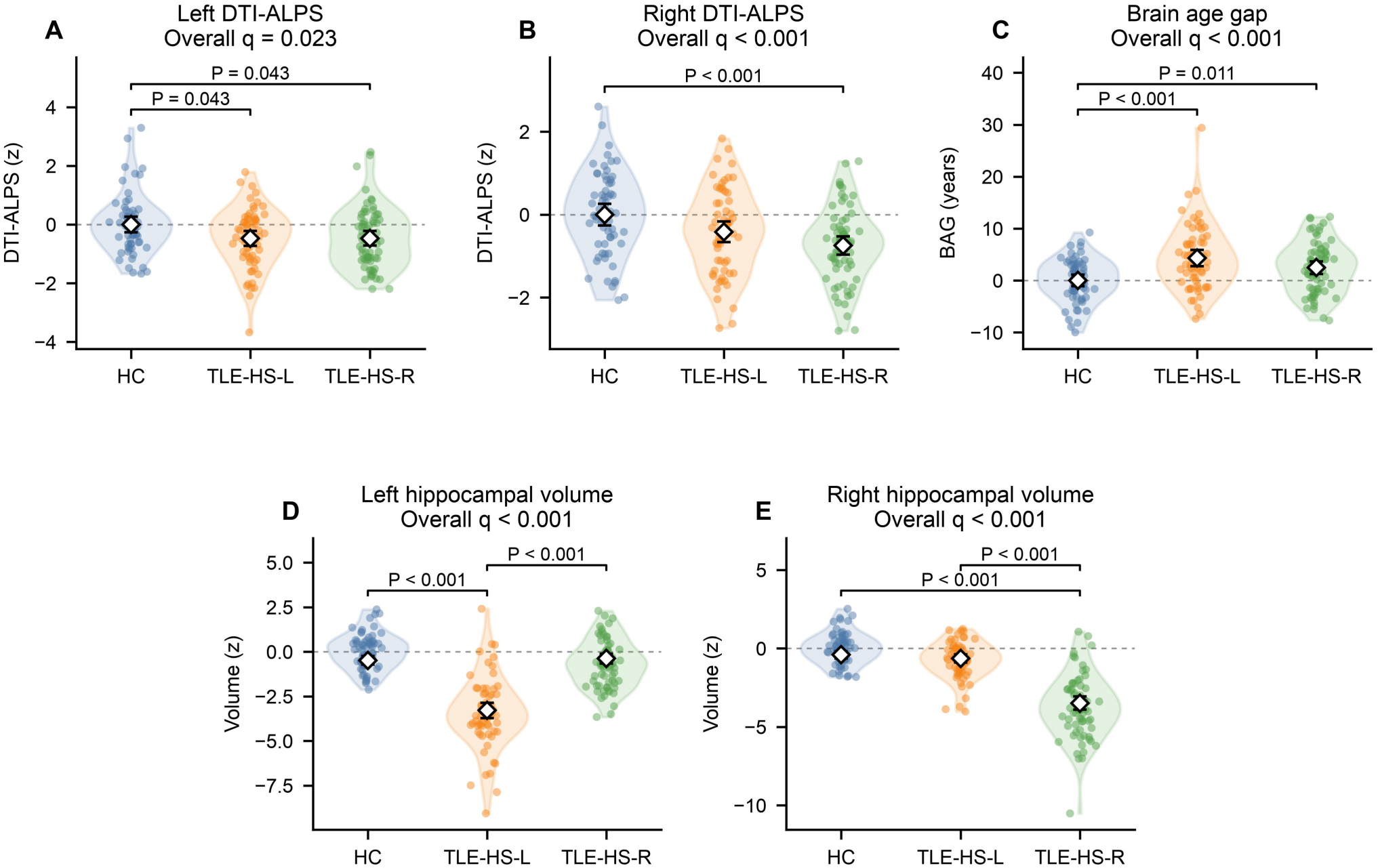
Group differences in DTI-ALPS, brain age gap, and hippocampal volume. Left and right diffusion tensor image analysis along the perivascular space (DTI-ALPS; A, B), brain age gap (BAG; C), and left and right hippocampal volume (D, E) in healthy controls (HC; *n* = 65), left-sided temporal lobe epilepsy with hippocampal sclerosis (TLE-HS-L; *n* = 65), and right-sided TLE-HS (TLE-HS-R; *n* = 70). Colored points and violin envelopes show individual observations and distributions; white diamonds and error bars represent covariate-adjusted group means and pointwise 95% confidence intervals (CIs). Models adjusted for age and sex, with total intracranial volume additionally included in hippocampal volume models. Group tests and CIs used Welch-type inference allowing unequal residual variances across groups. Overall *q* values reflect Benjamini–Hochberg false discovery rate correction across the five primary outcomes. Brackets denote pairwise contrasts meeting the within-outcome Holm-adjusted significance threshold (*P* < 0.05). Each hemisphere-specific panel compares the same anatomical side across groups, expressed in healthy-control standard deviations (*z*).

Left-hemisphere DTI-ALPS was lower in TLE-HS-L (−0.47, 95% CI −0.84 to −0.09) and TLE-HS-R (−0.47, 95% CI −0.84 to −0.09) compared to HC (both *P* = 0.043; patient contrast *P* = 0.997; Figure 1A). Right-hemisphere DTI-ALPS was lower in TLE-HS-R than in HC (−0.75, 95% CI −1.10 to −0.39, *P* < 0.001; Figure 1B), whereas TLE-HS-L versus HC (−0.41) and TLE-HS-R versus TLE-HS-L (−0.33) fell just above the Holm threshold (both *P* = 0.056).

Hippocampal atrophy corresponded to lesion side: relative to the matched control hemisphere, left hippocampal volume was lower in TLE-HS-L (−2.80, 95% CI −3.31 to −2.29) and right hippocampal volume was lower in TLE-HS-R (−3.08, 95% CI −3.58 to −2.57; both *P* < 0.001; Figure 1D, E), whereas contralateral comparisons with HC were nonsignificant (*P* = 0.209 in TLE-HS-L; *P* = 0.588 in TLE-HS-R). Adjusted BAG was higher in both TLE-HS-L (+4.28 years, 95% CI 2.32 to 6.24, *P* < 0.001) and TLE-HS-R (+2.46 years, 95% CI 0.74 to 4.18, *P* = 0.011) compared to HC (Figure 1C), with a right-minus-left difference of −1.82 years (95% CI −3.76 to 0.13, *P* = 0.067). Together, these results show lesion-concordant hippocampal atrophy, elevated BAG in both patient groups, and group-level DTI-ALPS reductions affecting the left hemisphere in both groups and both hemispheres in TLE-HS-R.

### Pairwise associations and lesion-side interactions

Next, we evaluated within-group pairwise associations across the nine-test FDR family (Figure 2). In TLE-HS-L, all three ipsilateral associations survived FDR correction. Specifically, a one-SD smaller ipsilateral hippocampus tracked a 1.31-year larger BAG (95% CI 0.43 to 2.20, partial *r* = −0.360, *P* = 0.004, *q* = 0.012; Figure 2H). A one-SD larger ipsilateral hippocampus tracked a 0.24-SD higher ipsilateral DTI-ALPS (95% CI 0.10 to 0.38, partial *r* = 0.405, *P* = 0.001, *q* = 0.010; Figure 2B), and a one-SD higher ipsilateral DTI-ALPS tracked a 2.23-year lower BAG (95% CI −3.71 to −0.75, partial *r* = −0.360, *P* = 0.004, *q* = 0.012; Figure 2E).

**Figure 2.**
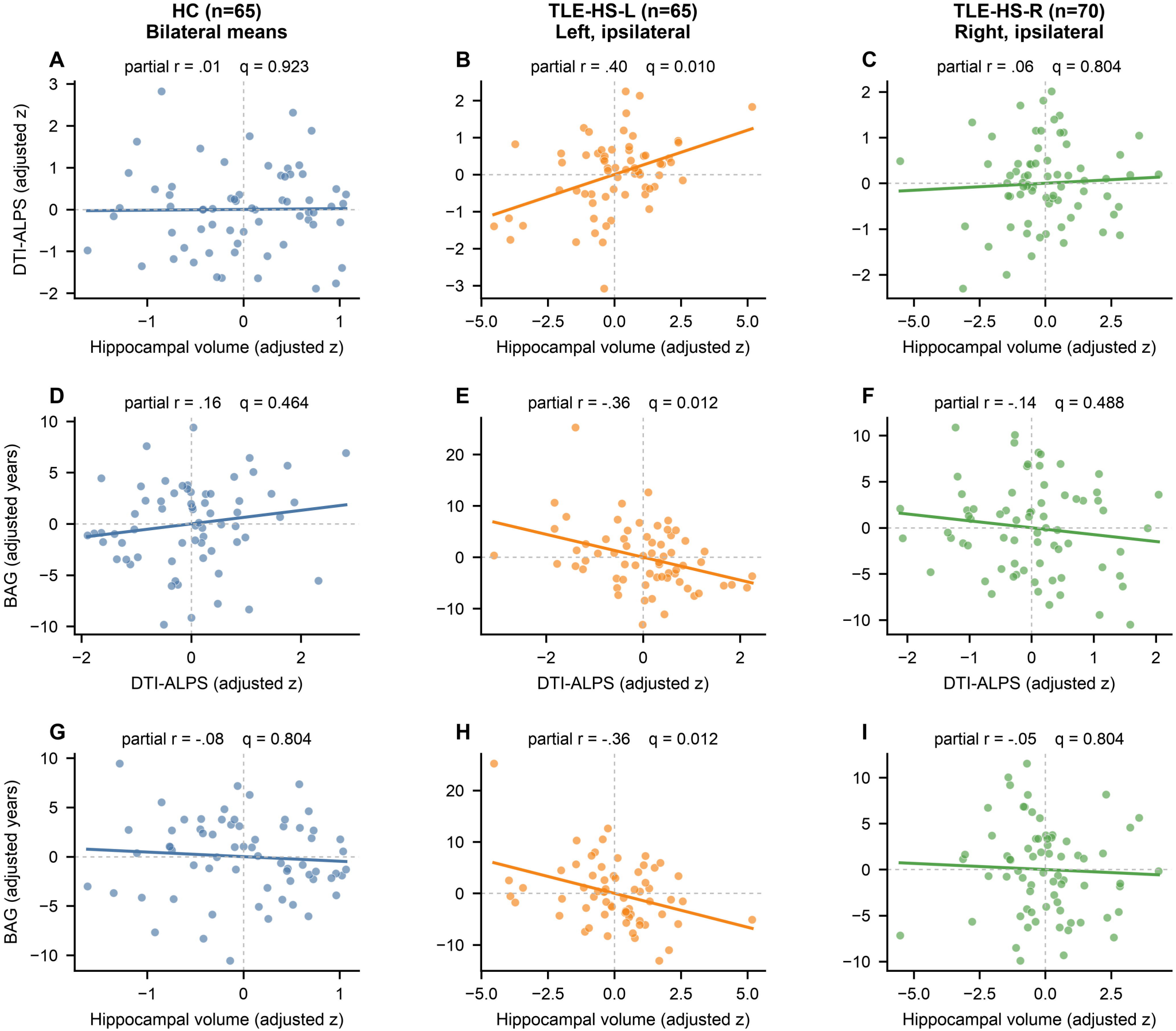
Within-group pairwise associations among hippocampal volume, DTI-ALPS, and brain age gap. Rows display associations between hippocampal volume and diffusion tensor image analysis along the perivascular space (DTI-ALPS; A–C), DTI-ALPS and brain age gap (BAG; D–F), and hippocampal volume and BAG (G–I). Columns represent healthy controls (HC; *n* = 65; bilateral means), left-sided temporal lobe epilepsy with hippocampal sclerosis (TLE-HS-L; *n* = 65; ipsilateral left hemisphere), and right-sided TLE-HS (TLE-HS-R; *n* = 70; ipsilateral right hemisphere). Points denote residuals after adjustment for age and sex, with additional adjustment for total intracranial volume in analyses involving hippocampal volume; lines indicate fitted within-group ordinary least-squares slopes. Partial *r* summarizes the correlation between covariate-adjusted residuals, and *q* values represent Benjamini–Hochberg false discovery rate-adjusted *P* values from ordinary least-squares slope tests across all nine associations. Values for hippocampal volume and DTI-ALPS are expressed in healthy-control standard deviations (*z*); BAG is expressed in years.

In contrast, no ipsilateral association reached significance in TLE-HS-R (hippocampus–BAG slope −0.13, 95% CI −0.86 to 0.59, partial *r* = −0.045, *q* = 0.804; hippocampus–DTI-ALPS 0.03, −0.10 to 0.16, partial *r* = 0.058, *q* = 0.804; DTI-ALPS–BAG −0.75, −2.09 to 0.60, partial *r* = −0.135, *q* = 0.488; Figure 2C, F, I). Similarly, no bilateral-mean association survived FDR correction in HC (all |partial *r*| ≤ 0.161, *q* ≥ 0.464; Figure 2A, D, G).

We then tested patient slope differences by lesion side. Right-minus-left slope differences were −0.158 for hippocampus–DTI-ALPS (95% CI −0.320 to 0.005, *q* = 0.086), 1.49 years per SD for DTI-ALPS–BAG (−0.49 to 3.47, *q* = 0.138), and 0.95 years per SD for hippocampus–BAG (−0.02 to 1.92, *q* = 0.086); none met the FDR threshold. Collectively, coherent ipsilateral coupling emerged in TLE-HS-L but not TLE-HS-R or HC, though direct slope interactions remained insignificant.

### Cross-sectional statistical indirect association

We next estimated the exploratory indirect association of ipsilateral hippocampal volume with BAG through ipsilateral DTI-ALPS (Figure 3). In years of BAG per control SD of hippocampal volume, *a* × *b* was −0.380 in TLE-HS-L (95% bootstrap CI −0.751 to −0.088) and −0.023 in TLE-HS-R (−0.166 to 0.124), with a left-minus-right difference of −0.357 (−0.755 to −0.039). In TLE-HS-L, conditional path *b* was −1.59 years per SD (pointwise 95% CI −3.18 to 0.003, *P* = 0.050), and direct path *c*′ attenuated from total slope *c* = −1.31 (*P* = 0.004) to −0.94 (*P* = 0.051; Figure 3A). In TLE-HS-R, all paths were nonsignificant (*a* = 0.03, *P* = 0.642; *b* = −0.75, 95% CI −2.12 to 0.61, *P* = 0.274; *c* = −0.13, *P* = 0.715; *c*′ = −0.11, *P* = 0.763; Figure 3B). Thus, a cross-sectional statistical indirect association through ipsilateral DTI-ALPS appeared in TLE-HS-L and not in TLE-HS-R.

**Figure 3.**
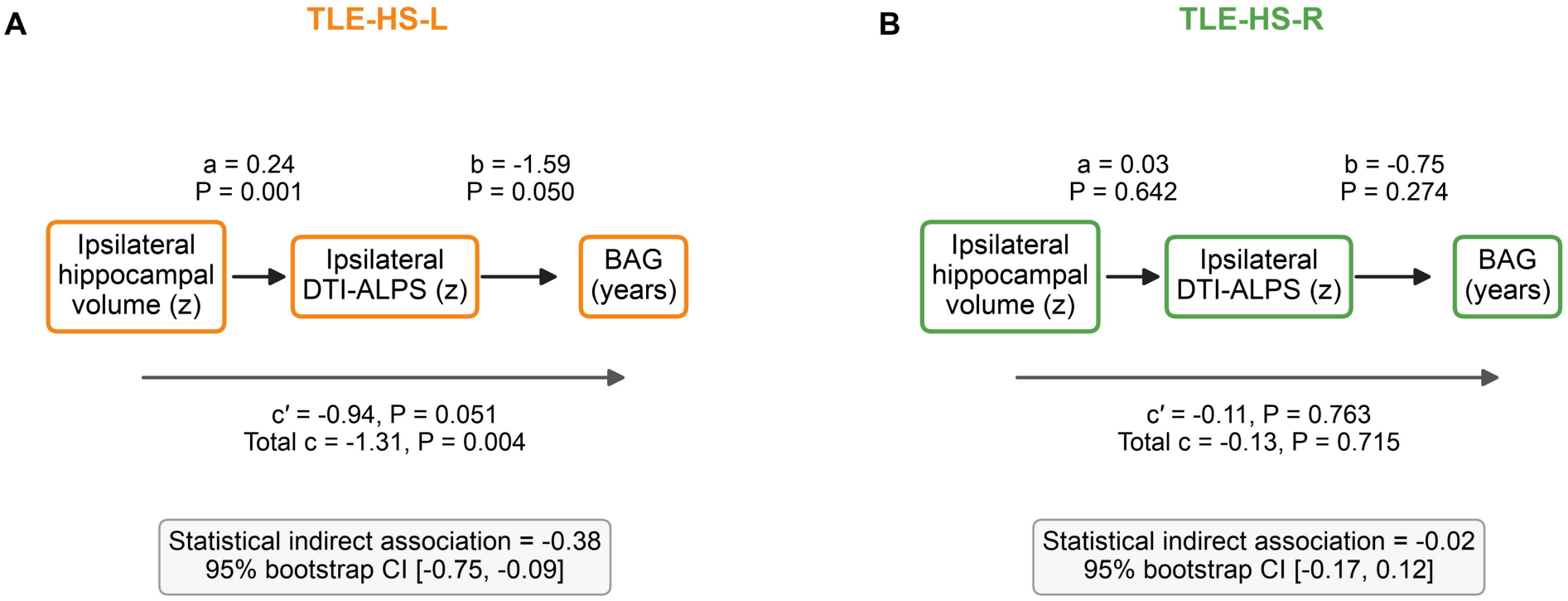
Cross-sectional statistical indirect association of ipsilateral hippocampal volume with brain age gap through ipsilateral DTI-ALPS. Path diagrams show left-sided temporal lobe epilepsy with hippocampal sclerosis (TLE-HS-L; *n* = 65; A) and right-sided TLE-HS (TLE-HS-R; *n* = 70; B). Path *a* denotes the regression slope of ipsilateral diffusion tensor image analysis along the perivascular space (DTI-ALPS) on ipsilateral hippocampal volume. Path *b* denotes the slope of brain age gap (BAG) on ipsilateral DTI-ALPS conditional on ipsilateral hippocampal volume. Paths *c* and *c*′ denote the total and direct slopes of BAG on ipsilateral hippocampal volume before and after including ipsilateral DTI-ALPS, respectively. All models adjusted for age, sex, and total intracranial volume. Individual path *P* values are from pointwise two-sided Student’s *t* tests in ordinary least-squares regressions. Statistical indirect estimates (*a* × *b*) and 95% percentile bootstrap confidence intervals (CIs) were derived from 50000 participant-level bootstrap resamples. Arrows represent cross-sectional regression specifications rather than established causal pathways. Hippocampal volume and DTI-ALPS are expressed in healthy-control standard deviations (*z*); BAG is expressed in years.

### Sensitivity analyses

Last, we evaluated robustness to age distribution differences and disease duration (Tables S2–S4). Adding a centered quadratic age term preserved all five omnibus tests (*q* ≤ 0.021; Table S2), with right-hemisphere DTI-ALPS differences of −0.41 for TLE-HS-L versus HC and −0.35 for TLE-HS-R versus TLE-HS-L (both *P* = 0.057; Table S3).

Within the common age range of 19–40 years (65 HC, 47 TLE-HS-L, and 56 TLE-HS-R), all five omnibus tests remained significant (*q* ≤ 0.015; Table S2). However, DTI-ALPS contrasts between TLE-HS-L and HC attenuated in both hemispheres (left −0.36, 95% CI −0.76 to 0.04, *P* = 0.158; right −0.32, *P* = 0.119; Table S3). By contrast, TLE-HS-R remained lower than HC bilaterally (left *P* = 0.012; right *P* < 0.001) and lower than TLE-HS-L on the right (−0.50, 95% CI −0.89 to −0.12, *P* = 0.023). Ipsilateral hippocampal loss (both *P* < 0.001) and elevated BAG persisted in both TLE-HS-L (+4.16 years, 95% CI 2.19 to 6.14) and TLE-HS-R (+2.69 years, 95% CI 0.93 to 4.46).

Across all 135 patients, disease duration showed no linear association with ipsilateral DTI-ALPS *z* scores (Pearson *r* = 0.013, 95% CI −0.156 to 0.182). Accordingly, adding disease duration to the exploratory indirect models yielded nearly identical estimates: −0.367 in TLE-HS-L (95% bootstrap CI −0.762 to −0.077) and −0.018 in TLE-HS-R (−0.158 to 0.136; Table S4). Together, bilateral BAG elevation, ipsilateral atrophy, bilateral DTI-ALPS reductions in TLE-HS-R, and the left-sided indirect estimate persisted across sensitivity checks, whereas case–control DTI-ALPS contrasts in TLE-HS-L were sensitive to age-range restriction.

## Discussion

In this cross-sectional neuroimaging study of 200 participants, we examined how focal hippocampal atrophy, DTI-ALPS, and whole-brain structural brain age relate in unilateral TLE-HS. Both patient groups showed lesion-concordant hippocampal atrophy and elevated BAG compared to controls. Left-hemisphere DTI-ALPS was lower in both groups in the full sample, whereas TLE-HS-R showed bilateral reductions persisting within ages 19–40 years. Within-group analyses revealed coherent coupling in TLE-HS-L: smaller ipsilateral hippocampal volume tracked lower DTI-ALPS and larger BAG, and lower DTI-ALPS tracked larger BAG. Accordingly, the exploratory indirect estimate through ipsilateral DTI-ALPS was negative in TLE-HS-L (95% bootstrap CI excluding zero), near zero in TLE-HS-R (CI spanning zero), and differed between groups in bootstrap comparison. Nevertheless, no direct pairwise slope interaction survived FDR correction, warranting measured interpretation of lateralized slope differences.

Converging histologic, experimental, and neuroimaging evidence offers a plausible physiological framework for why ipsilateral DTI-ALPS might link focal hippocampal atrophy to whole-brain BAG. In resected human sclerotic hippocampi, CA1 neuronal loss and reactive gliosis are accompanied by reduced aquaporin-4 labeling at perivascular astrocytic endfeet despite higher overall aquaporin-4 protein abundance.^35^ This perivascular redistribution provides a tissue-level reason to investigate altered fluid exchange in TLE-HS. In a mouse model of temporal lobe epilepsy, experimentally enhancing fluid transport was accompanied by reduced gliosis and fewer spontaneous seizures.^36^ Although DTI-ALPS samples periventricular white matter rather than hippocampal parenchyma, Lee and colleagues observed lower DTI-ALPS in TLE-HS compared to controls (1.497 vs. 1.668) even contralateral to sclerosis.^37^ This finding shows that perivascular diffusion alterations extend beyond the epileptogenic focus. Furthermore, human aging studies link advancing age to slower clearance and link lower DTI-ALPS to cortical thinning: intrathecal tracer MRI linked older age to slower clearance in a clinical cohort,^38^ and lower DTI-ALPS tracked thinner left entorhinal cortex and contributed to a statistical indirect association between age and left entorhinal thickness in older adults.^39^ It is plausible that focal hippocampal injury coincides with wider perivascular fluid disruption that, in turn, tracks diffuse structural aging captured by BAG. Because T1-based BAG also incorporates hippocampal morphology, evaluating conditional path *b* after accounting for ipsilateral hippocampal volume probes whether DTI-ALPS carries variance beyond local tissue loss. In TLE-HS-L, this conditional slope remained inverse (−1.59 years per SD), though its pointwise CI marginally included zero (*P* = 0.050), leaving an independent contribution tentative.

Why this hippocampal–DTI-ALPS–BAG coupling emerged in TLE-HS-L but not TLE-HS-R remains an open question, particularly given robust bilateral DTI-ALPS reductions and elevated BAG in TLE-HS-R. Several anatomical and network asymmetries offer testable hypotheses. First, the human hippocampus is structurally asymmetric at baseline: the right hippocampus is typically larger than the left, including in our controls (mean difference 0.254 mL; Table S5), and this asymmetry varies with age.^40, 41^ Second, left and right mesial temporal systems differ in functional organization and disease-related reorganization. Verbal and nonverbal memory engage partly overlapping medial temporal circuits,^42^ and functional MRI shows distinct bilateral network disruptions in left- versus right-sided mesial temporal lobe epilepsy.^16^ Moreover, cross-sectional event-based modeling in TLE-HS places ipsilateral volume loss and increased hippocampal asymmetry early in the estimated sequence of structural abnormalities.^43^ Third, DTI-ALPS itself shows baseline hemispheric asymmetry: raw right-hemisphere DTI-ALPS was lower than left across our cohort (1.701 vs. 1.779; Table S5), mirroring Zhao and colleagues, who likewise reported lower right than left DTI-ALPS in controls and right-sided TLE alongside bilateral reductions in right-sided TLE and left-sided reductions in left-sided TLE.^17^ Conceivably, these baseline asymmetries and left-hemisphere network architectures shape how tightly focal injury couples to periventricular diffusion and BAG. Because pairwise slope interactions did not pass FDR correction, however, this lateralized interpretation remains a hypothesis for confirmation in larger cohorts.

Our group-level results agree with prior TLE-HS studies reporting bilateral DTI-ALPS reductions^44, 45^ and lower bilateral mean DTI-ALPS in TLE-HS than in TLE without hippocampal sclerosis.^46^ Notably, contralateral left DTI-ALPS was reduced in TLE-HS-R despite little contralateral hippocampal volume difference from controls; thus, DTI-ALPS reductions can extend beyond the hemisphere of overt hippocampal atrophy. In contrast, a mixed focal drug-resistant epilepsy cohort showed little evidence of a group difference.^47^ Our BAG elevations (+4.28 and +2.46 years) match prior structural MRI studies in TLE, where numerical left–right ordering has varied.^6, 48^ Coexisting bilateral BAG elevation and left-restricted coupling suggest that structural brain aging in TLE-HS involves multiple pathways, with perivascular diffusion representing one candidate correlate.

Within-group correlations across studies demonstrate the importance of hemispheric alignment and cohort selection. Our positive ipsilateral volume–DTI-ALPS association in TLE-HS-L agrees in direction with the ipsilateral association reported across lesion sides by Kuang and colleagues.^14^ By contrast, Huang and colleagues found no clear association between ipsilateral DTI-ALPS and ipsilateral hippocampal volume relative to intracranial volume in a smaller unilateral TLE cohort,^49^ and Chen and colleagues observed minimal correlation (*r* = 0.106) when pairing ipsilateral hippocampal volume relative to intracranial volume with bilateral mean DTI-ALPS.^45^ Similarly, we found no linear association between disease duration and ipsilateral DTI-ALPS (*r* = 0.013, 95% CI −0.156 to 0.182), matching the null result of Lee and colleagues^37^ and the weaker ipsilateral duration correlation in Kuang and colleagues’ cohort, where duration correlated more strongly with bilateral mean than with ipsilateral DTI-ALPS.^14^ Although a meta-analysis estimated inverse duration associations across epilepsy (*r* = −0.37) and in TLE (*r* = −0.30, 95% CI −0.54 to −0.02),^50^ and Xie and colleagues observed an inverse ipsilateral correlation in surgically confirmed TLE-HS,^44^ cohort composition and hemispheric aggregation likely contribute to these discrepancies.

## Limitations

Several methodological considerations are pertinent to this study. First, hippocampal volume, DTI-ALPS, and BAG were assessed at a single visit. Cross-sectional data cannot resolve temporal ordering or causal mediation, and single-timepoint BAG captures structural age deviation rather than longitudinal aging rate. Second, because hippocampal volume and BAG derive from the same T1-weighted scan, they may share local structural variance; although we explicitly tested conditional path *b* adjusting for ipsilateral hippocampal volume, its pointwise interval marginally included zero. Third, DTI-ALPS is an indirect diffusion-derived proxy influenced by crossing fibers and white matter geometry, with limited correspondence to direct intrathecal tracer clearance,^51, 52^ and we lacked paired cerebrospinal fluid, histologic, or genetic markers to test clearance directly. Last, patients came from a single-center presurgical cohort, limiting generalization to community settings, and controls were younger than patients, with left-sided DTI-ALPS contrasts attenuating within ages 19–40 years. Exploratory indirect estimates used pointwise bootstrap CIs and warrant external replication.

## Clinical Relevance or Future Directions

Because DTI-ALPS can be computed from suitable diffusion tensor imaging data without contrast injection, combining it with hippocampal volumetry and BAG offers a noninvasive approach to probe whether patients with comparable focal atrophy differ in broader brain aging. Longitudinal imaging in age-comparable cohorts is needed to test whether hippocampal atrophy and DTI-ALPS declines precede BAG increases. Perioperative imaging before and after surgery could examine whether these relationships shift with seizure outcomes, while multishell fiber dispersion metrics, sleep assessments, and independent cerebrospinal fluid markers could clarify the processes underlying the DTI-ALPS signal. In summary, although both left- and right-sided TLE-HS exhibit ipsilateral hippocampal atrophy and elevated BAG, a coherent ipsilateral hippocampal–DTI-ALPS–BAG association and cross-sectional indirect pathway emerge in left-sided TLE-HS. These findings motivate longitudinal, multimodal evaluation of perivascular diffusion as a candidate imaging marker of global structural vulnerability in TLE-HS.

## Key Points

- Patients with unilateral temporal lobe epilepsy and hippocampal sclerosis (TLE-HS) had higher brain age gap (BAG) than healthy controls.
- Diffusion tensor image analysis along the perivascular space (DTI-ALPS) was lower bilaterally in right-sided TLE-HS across age analyses.
- In left-sided TLE-HS, smaller ipsilateral hippocampal volume was indirectly associated with larger BAG through ipsilateral DTI-ALPS.
- Direct pairwise slope differences between lesion sides did not survive multiple-testing correction, and DTI-ALPS did not track duration.

## Acknowledgements

This work was supported by the National Natural Science Foundation of China (Grant No. 82271491 and W2521183). We thank the clinical and imaging staff at Jinling Hospital, Nanjing University School of Medicine, for participant recruitment and MRI acquisition. ChatGPT

(OpenAI) assisted with translation and language editing. The authors take full responsibility for the content of the manuscript.

## Data Availability Statement

The statistical analysis scripts used in this study are publicly available on Zenodo (https://doi.org/10.5281/zenodo.25075862). Derived imaging measures and clinical data are available from the corresponding author upon reasonable request. Raw neuroimaging data are not publicly available due to institutional ethical restrictions and participant privacy concerns.

## Ethical Publication Statement

We confirm that we have read the Journal’s position on issues involved in ethical publication and affirm that this report is consistent with those guidelines.

## Ethical statement summary

Approved by the Institutional Review Board of Jinling Hospital, Nanjing University School of Medicine; written informed consent was obtained from all participants.

## Data availability

Statistical analysis scripts are publicly available on Zenodo (https://doi.org/10.5281/zenodo.25075862); derived data are available from the corresponding author upon reasonable request.

## Supporting Information Captions

**Table S1.** Standard MRI acquisition protocol, diffusion preprocessing settings, and DTI-ALPS implementation details.

**Table S2.** Omnibus Welch–James group tests in the quadratic-age and common-age (19–40 years) sensitivity analyses.

**Table S3.** Covariate-adjusted pairwise group differences in the quadratic-age and common-age (19–40 years) sensitivity analyses.

**Table S4.** Cross-sectional statistical indirect associations with additional adjustment for disease duration.

**Table S5.** Descriptive raw neuroimaging measures and healthy-control standardization parameters.

