## Supplementary Information (Tables S1-S5) for "Smaller hippocampal volume is indirectly associated with a larger brain age gap through DTI-ALPS in left-sided temporal lobe epilepsy with hippocampal sclerosis"

### Table S1. Standard MRI acquisition protocol and diffusion preprocessing settings

| **Parameter** | **Setting** |
| --- | --- |
| Scanner and head coil | 3.0 T Siemens MAGNETOM TrioTim with an eight-channel phased-array head coil |
| Diffusion sequence | Axial single-shot echo-planar imaging |
| Diffusion TR, TE, and flip angle | 6100 ms, 93 ms, and 90° |
| Diffusion field of view and slices | 240 × 240 mm², 45 contiguous 3-mm slices |
| Diffusion phase encoding | Anterior to posterior |
| Diffusion phase-encoding matrix | 128 at acquisition and 256 at reconstruction |
| Standard diffusion sampling | Four repetitions of one *b* = 0 volume and 30 directions at *b* = 1000 s/mm² (124 volumes) |
| T1-weighted sequence | Sagittal 3D magnetization-prepared rapid gradient-echo |
| T1-weighted TR and flip angle | 2300 ms and 9° |
| T1-weighted field of view, matrix, and slices | 256 × 256 mm², 256 × 256, 176 slices at 1-mm thickness |
| Diffusion preprocessing pipeline | QSIPrep 1.1.1 |
| Denoising and Gibbs ringing removal | MRtrix3 *dwidenoise* (MP-PCA) and the RPG method |
| Motion and eddy-current correction | FSL *eddy* with an affine eddy-current model |
| Susceptibility distortion correction | Fieldmap-free symmetric normalization (SyN) workflow |
| Bias field correction | Applied in the final preprocessing stage |
| Anatomical alignment and output grid | Rigid diffusion-to-T1 alignment, resampled to 1.2-mm isotropic voxels in individual ACPC space |

ACPC, anterior commissure–posterior commissure; MP-PCA, Marchenko–Pastur principal component analysis; RPG, removal of partial Fourier-induced Gibbs ringing; TE, echo time; TR, repetition time.

#### DTI-ALPS implementation note

The automated batch workflow received preprocessed ACPC-space diffusion images and corresponding gradient tables (bval and bvec files) and was executed with flags -d 0 -e 0 -t 1 for template-space analysis without repeating denoising, Gibbs ringing removal, or eddy-current correction. The -r option specified the four fixed 2.5-mm-radius spherical masks (L_SCR, R_SCR, L_SLF, and R_SLF) provided in the ROIs_JHU_ALPS directory of the archived implementation (https://github.com/gbarisano/alps).

### Table S2. Omnibus group tests in the age sensitivity analyses

| **Outcome** | **Quadratic age, *F* (df)** | **Quadratic age, *q*** | **Common age (19–40 years), *F* (df)** | **Common age (19–40 years), *q*** |
| --- | --- | --- | --- | --- |
| Left DTI-ALPS | 3.98 (2, 131.29) | 0.021 | 4.36 (2, 103.04) | 0.015 |
| Right DTI-ALPS | 9.01 (2, 130.26) | < 0.001 | 9.76 (2, 102.39) | < 0.001 |
| BAG | 9.71 (2, 125.17) | < 0.001 | 9.83 (2, 96.63) | < 0.001 |
| Left hippocampal volume | 73.44 (2, 109.93) | < 0.001 | 59.10 (2, 83.66) | < 0.001 |
| Right hippocampal volume | 83.20 (2, 116.77) | < 0.001 | 73.30 (2, 90.67) | < 0.001 |

Quadratic-age models included all 200 participants. The common-age sensitivity analysis included 168 participants aged 19–40 years (65 HC, 47 TLE-HS-L, and 56 TLE-HS-R). All models adjusted for age and sex, and hippocampal volume models additionally adjusted for total intracranial volume. Omnibus *F* statistics and denominator degrees of freedom (df) use the Welch–James approximation allowing group-specific residual variances. The *q* values reflect Benjamini–Hochberg false discovery rate correction across the five outcomes within each sensitivity analysis. BAG, brain age gap; DTI-ALPS, diffusion tensor image analysis along the perivascular space; HC, healthy controls; TLE-HS-L, left-sided temporal lobe epilepsy with hippocampal sclerosis; TLE-HS-R, right-sided temporal lobe epilepsy with hippocampal sclerosis.

### Table S3. Covariate-adjusted pairwise differences in the age sensitivity analyses

| **Outcome** | **Contrast** | **Quadratic age, difference (95% CI)** | **Quadratic age, *P*** | **Common age (19–40 years), difference (95% CI)** | **Common age (19–40 years), *P*** |
| --- | --- | --- | --- | --- | --- |
| Left DTI-ALPS | TLE-HS-L − HC | −0.47 (−0.83 to −0.10) | 0.040 | −0.36 (−0.76 to 0.04) | 0.158 |
| Left DTI-ALPS | TLE-HS-R − HC | −0.47 (−0.85 to −0.10) | 0.040 | −0.58 (−0.98 to −0.19) | 0.012 |
| Left DTI-ALPS | TLE-HS-R − TLE-HS-L | −0.01 (−0.36 to 0.34) | 0.963 | −0.23 (−0.63 to 0.18) | 0.271 |
| Right DTI-ALPS | TLE-HS-L − HC | −0.41 (−0.78 to −0.04) | 0.057 | −0.32 (−0.72 to 0.08) | 0.119 |
| Right DTI-ALPS | TLE-HS-R − HC | −0.76 (−1.11 to −0.40) | < 0.001 | −0.82 (−1.19 to −0.45) | < 0.001 |
| Right DTI-ALPS | TLE-HS-R − TLE-HS-L | −0.35 (−0.67 to −0.02) | 0.057 | −0.50 (−0.89 to −0.12) | 0.023 |
| BAG | TLE-HS-L − HC | 4.27 (2.30 to 6.25) | < 0.001 | 4.16 (2.19 to 6.14) | < 0.001 |
| BAG | TLE-HS-R − HC | 2.49 (0.76 to 4.22) | 0.010 | 2.69 (0.93 to 4.46) | 0.006 |
| BAG | TLE-HS-R − TLE-HS-L | −1.78 (−3.74 to 0.18) | 0.075 | −1.47 (−3.54 to 0.60) | 0.162 |
| Left hippocampal volume | TLE-HS-L − HC | −2.81 (−3.32 to −2.29) | < 0.001 | −2.72 (−3.25 to −2.20) | < 0.001 |
| Left hippocampal volume | TLE-HS-R − HC | 0.10 (−0.30 to 0.51) | 0.615 | −0.10 (−0.53 to 0.33) | 0.649 |
| Left hippocampal volume | TLE-HS-R − TLE-HS-L | 2.91 (2.40 to 3.41) | < 0.001 | 2.62 (2.07 to 3.17) | < 0.001 |
| Right hippocampal volume | TLE-HS-L − HC | −0.23 (−0.60 to 0.14) | 0.214 | −0.01 (−0.36 to 0.34) | 0.967 |
| Right hippocampal volume | TLE-HS-R − HC | −3.06 (−3.56 to −2.57) | < 0.001 | −3.09 (−3.64 to −2.54) | < 0.001 |
| Right hippocampal volume | TLE-HS-R − TLE-HS-L | −2.83 (−3.31 to −2.35) | < 0.001 | −3.08 (−3.60 to −2.56) | < 0.001 |

Estimates for hippocampal volume and DTI-ALPS are expressed in healthy-control standard deviations for the corresponding anatomical hemisphere; BAG estimates are expressed in years. Pointwise 95% confidence intervals (CIs) use Welch–Satterthwaite degrees of freedom. *P* values reflect Holm correction across the three contrasts within each outcome. BAG, brain age gap; DTI-ALPS, diffusion tensor image analysis along the perivascular space; HC, healthy controls; TLE-HS-L, left-sided temporal lobe epilepsy with hippocampal sclerosis; TLE-HS-R, right-sided temporal lobe epilepsy with hippocampal sclerosis.

### Table S4. Cross-sectional statistical indirect association with additional adjustment for disease duration

| **Group** | **Indirect estimate (95% bootstrap CI)** | **Total slope *c* (95% CI)** | ***a* *P*** | ***b* *P*** | ***c* *P*** | ***c′* *P*** |
| --- | --- | --- | --- | --- | --- | --- |
| TLE-HS-L (*n* = 65) | −0.367 (−0.762 to −0.077) | −1.35 (−2.23 to −0.47) | < 0.001 | 0.072 | 0.003 | 0.044 |
| TLE-HS-R (*n* = 70) | −0.018 (−0.158 to 0.136) | −0.03 (−0.81 to 0.75) | 0.732 | 0.285 | 0.936 | 0.973 |

Estimates are expressed in years of brain age gap per healthy-control standard deviation of ipsilateral hippocampal volume. Indirect estimate confidence intervals (CIs) are 95% percentile intervals from 50000 participant-level bootstrap resamples. Total-slope CIs and individual path *P* values are pointwise, derived from two-sided Student’s *t* tests in ordinary least-squares regressions adjusting for age, sex, total intracranial volume, and disease duration. Path definitions correspond to Figure 3. TLE-HS-L, left-sided temporal lobe epilepsy with hippocampal sclerosis; TLE-HS-R, right-sided temporal lobe epilepsy with hippocampal sclerosis.

### Table S5. Descriptive raw neuroimaging measures and healthy-control standardization parameters

| **Measure** | **HC (*n* = 65)** | **TLE-HS-L (*n* = 65)** | **TLE-HS-R (*n* = 70)** | **Full cohort (*N* = 200)** |
| --- | --- | --- | --- | --- |
| Left DTI-ALPS | 1.837 (0.183) | 1.751 (0.185) | 1.751 (0.185) | 1.779 (0.188) |
| Right DTI-ALPS | 1.780 (0.198) | 1.696 (0.201) | 1.632 (0.178) | 1.701 (0.201) |
| Bilateral mean DTI-ALPS | 1.809 (0.166) | 1.724 (0.165) | 1.692 (0.157) | 1.740 (0.169) |
| Left hippocampal volume, mL | 3.259 (0.243) | 2.422 (0.488) | 3.092 (0.322) | 2.928 (0.510) |
| Right hippocampal volume, mL | 3.513 (0.263) | 3.314 (0.309) | 2.526 (0.528) | 3.103 (0.580) |
| Bilateral mean hippocampal volume, mL | 3.386 (0.249) | 2.868 (0.348) | 2.809 (0.392) | 3.016 (0.423) |
| Age-adjusted BAG, years | 0.000 (4.079) | 4.325 (6.254) | 2.470 (4.943) | 2.270 (5.429) |

Values are unadjusted mean (sample standard deviation). Healthy-control (HC) hemisphere-specific means and sample standard deviations served as the reference parameters for *z*-score standardization of left and right DTI-ALPS and hippocampal volumes; HC bilateral mean parameters served as the reference for control within-group standardization. In HC, mean right-minus-left hippocampal volume difference was 0.254 mL (SD 0.098 mL). BAG, brain age gap; DTI-ALPS, diffusion tensor image analysis along the perivascular space; TLE-HS-L, left-sided temporal lobe epilepsy with hippocampal sclerosis; TLE-HS-R, right-sided temporal lobe epilepsy with hippocampal sclerosis.
